# Incremental Prognostic Value of Automated Quantitative EEG in Emergency Department Patients With Altered Consciousness

**DOI:** 10.64898/2026.12.05.26369731

**Authors:** Woo-Jin Lee, Tae-Wook Jang, Hyo-Jin Park, Jae-So Cho, Joong-Hee Kim, Hyung Seok Kook, Dong-Wan Kang, Han Gil Jeong, Yong Soo Kim, Hunmin Kim

## Abstract

**Objective:** To determine whether automated quantitative electroencephalography (EEG) analysis provides incremental prognostic and etiologic information beyond baseline clinical variables in emergency department patients with altered consciousness, and to assess the sources and retention of this information in simplified EEG representations.

**Methods:** We analyzed 4,141 emergency department encounters in 3,743 patients (2007–2022) with EEG performed for altered consciousness. Fully automated preprocessing and feature extraction generated 3,944 recording-level features from 29 quantitative EEG measures across 17 spatial units and up to 90 artifact-clean 10-second epochs. Models with eight clinical variables alone or with added EEG were compared using patient-grouped five-fold cross-validation. Incremental value was quantified by the difference in the area under the receiver operating characteristic curve (ΔAUROC). Retraining-based analyses assessed feature contributions and information retention with reduced EEG representations.

**Results:** Adding EEG increased AUROC for death or prolonged hospitalization from 0.716 to 0.748 (ΔAUROC, 0.032; 95% confidence interval [CI], 0.019–0.044) and for poor functional outcome from 0.897 to 0.919 (ΔAUROC, 0.021; 95% CI, 0.013–0.029), but did not significantly improve discrimination of structural etiology in the primary model (ΔAUROC, 0.015; 95% CI, −0.008 to 0.034). Random forests showed a larger structural-etiology increment (ΔAUROC, 0.059; 95% CI, 0.032–0.085). Although macro-averaged AUROC for etiologic classification increased, recall for structural etiology declined from 0.474 to 0.207. Global, time-averaged features captured most of the prognostic increment, with only small changes after removal of individual feature families. Most of this increment was retained with eight electrodes; reducing EEG duration to 120 seconds retained 83–86% of the full-duration increment.

**Significance:** Automated quantitative EEG analysis provides modest but consistent prognostic information beyond baseline clinical variables in emergency department patients with altered consciousness, whereas evidence of incremental value for etiologic classification was model-dependent. Retention of this information in simplified representations supports prospective evaluation of reduced-electrode and short-duration EEG acquisition.

**Key Points:**

▯ Beyond clinical variables, automated quantitative EEG analysis improved discrimination for death or prolonged hospitalization and poor functional outcome.
▯ Evidence of incremental value for structural etiology was model-dependent.
▯ Most incremental prognostic value was retained with eight electrodes or 120 seconds of EEG data.

## INTRODUCTION

Acute altered consciousness accounts for 5% to 10% of adult emergency department presentations and is associated with substantial mortality and healthcare use.^1,2^ Recent cohorts have reported prolonged emergency department and hospital stays, intensive care admission in approximately one-quarter of patients, and mortality rates of 19% to 24%.^3,4^ The heterogeneity of underlying etiologies and outcomes makes both etiologic assessment and prognostication central to early management.^5^ However, impaired consciousness can limit history-taking and neurological examination, and prognostication based on clinical examination alone may be limited.^6^

Electroencephalography (EEG) provides a noninvasive and repeatable means of assessing cerebral function at the bedside.^7^ Rapid-response and point-of-care systems have expanded its availability in emergency departments and intensive care units,^8–10^ while reduced-electrode and wearable systems offer potential applications in prehospital care.^11–13^ These systems have been used primarily for seizure detection.^14^ Evidence supporting their use for broader etiologic assessment remains limited.^15^ Whether automated quantitative analysis of EEG can provide additional information beyond routinely available clinical variables, either for prognostication or for etiologic classification, remains unclear.

We therefore assessed the incremental prognostic and etiologic value of automated quantitative EEG analysis. Using a fully automated pipeline without manual editing or expert annotation, we derived a comprehensive spatiotemporal EEG representation to predict death or prolonged hospitalization and poor functional outcome at discharge, and to classify etiology in a large cohort of emergency department patients with altered consciousness. We further assessed the contributions of individual EEG components through retraining-based ablation analyses and examined whether incremental value was preserved with fewer electrodes, shorter recordings, and smaller feature sets.

## MATERIALS AND METHODS

### Study population

Consecutive emergency department encounters at Seoul National University Bundang Hospital from 2007 through 2022 were identified from a structured case-review registry. Encounters were included if patients presented with acute altered consciousness, as determined by the attending emergency physician, and underwent routine EEG during the same emergency department stay. EEG was obtained at the discretion of the treating physicians to assess the level of consciousness and to detect seizure activity, regardless of the severity, duration, or suspected etiology of altered consciousness. Patients who had regained alertness by EEG acquisition remained eligible (Supplementary Methods S1). Encounters were excluded if the etiology could not be classified or if clinical, imaging, or EEG data were insufficient for analysis. Of the 5,493 screened encounters, 4,141 encounters in 3,743 patients were included in the analysis (Figure 1). The study was approved by the institutional review board of Seoul National University Bundang Hospital (B-2511-1008-114), which waived the requirement for written informed consent because of the retrospective study design and the use of de-identified data.

**Figure 1.**
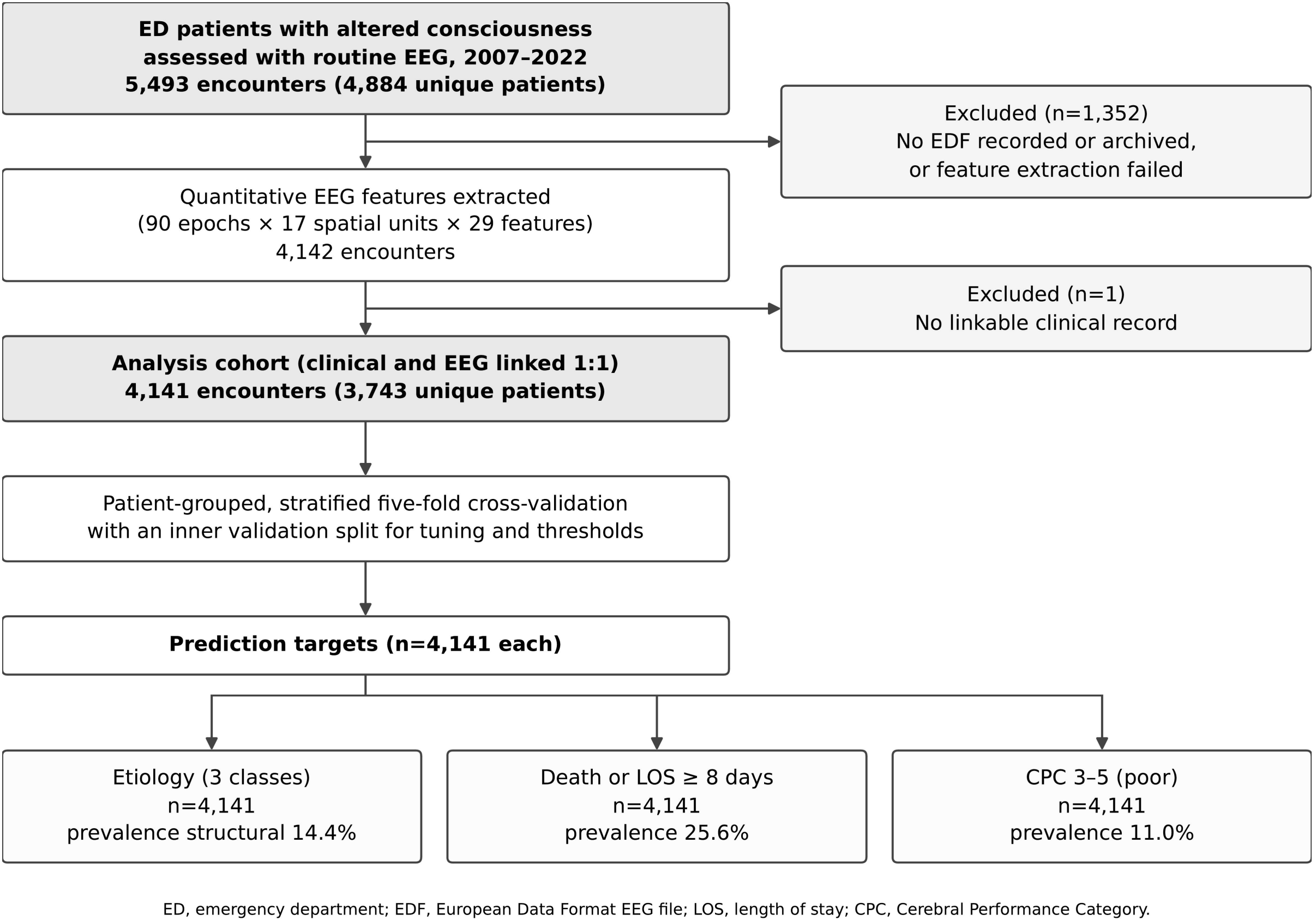
Flow diagram of emergency department encounters from screening to inclusion in the analytic cohort. Encounters were excluded when no usable EEG feature set could be derived or when the EEG could not be linked to a clinical record. Abbreviations: CPC, Cerebral Performance Category; ED, emergency department; EDF, European Data Format; EEG, electroencephalography; LOS, length of stay.

### Clinical variables and outcomes

The clinical model included eight variables available at the time of EEG acquisition: age, sex, Glasgow Coma Scale (GCS) total score at EEG acquisition, and five comorbidities (chronic kidney disease,^16^ cerebrovascular disease, dementia, liver disease,^17^ and substance use disorder). Clinical data were obtained from structured case-review records completed by the treating physicians, and comorbidities were ascertained from disease-specific institutional registries.

Death or prolonged hospitalization was defined as in-hospital death or a length of stay of 8 days or longer, corresponding to the 75th percentile of hospital length of stay in the analytic cohort. This threshold was selected before model development because no established cutoff exists for this population. Death was included in the composite outcome to avoid classifying patients who died early as having a favorable outcome based on a short hospital stay. Poor functional outcome was defined as a Cerebral Performance Category (CPC) score of 3–5 at discharge.^18^ Etiology was determined as the proximate cause of altered consciousness through review of medical records, including neuroimaging findings, by two physicians, a neurologist (W.-J.L.) and an emergency physician (J.-H.K.), and classified as diffuse/toxic-metabolic, seizure-related, or structural (Supplementary Methods S1). Structural etiology included infratentorial lesions.

Structural etiology was the primary class of interest because its early identification may inform acute management.

### EEG acquisition and quantitative EEG features

Routine EEG was acquired using Grass-Twin (Grass Technologies, West Warwick, RI, USA) or Nicolet (Natus Neurology, Middleton, WI, USA) systems with 21 channels arranged according to the international 10–20 system, sampled at 200 Hz, and referenced to a common average. The median recording duration was 30 minutes. Preprocessing was fully automated using MNE-Python^19^ and AutoReject,^20^ without manual editing. Signals were band-pass filtered at 1–99 Hz, and cardiac and ocular artifacts were removed using independent component analysis.^21^ Recordings were then segmented into 10-second epochs, with contaminated epochs or channels rejected or repaired using AutoReject. Up to 90 artifact-clean epochs were selected from the end of each recording, providing up to 15 minutes of EEG data, and were band-pass filtered at 1–40 Hz for feature extraction.

For each epoch, 29 quantitative EEG features spanning six families—amplitude, band power, spectral summary, complexity, connectivity, and graph measures—were derived for 17 spatial units, comprising 16 scalp electrodes and the whole-head mean.^22–24^ The resulting 493 epoch-level measurements were summarized across epochs using eight statistics: mean, standard deviation, minimum, maximum, median, linear slope, mean absolute successive difference, and the difference between second-half and first-half means. This yielded 3,944 recording-level features per encounter (Supplementary Methods S2).

### Model development and validation

The clinical and clinical-plus-EEG models were trained using the same XGBoost modeling framework with a prespecified configuration (Supplementary Methods S2). Tree-based learners were selected to accommodate the high dimensionality, intercorrelation, and heterogeneous scales of the EEG features, as well as potential nonlinear associations. Random forests have been used to combine quantitative EEG features for outcome prediction after cardiac arrest.^25,26^ Their performance has also been evaluated across diverse datasets.^27^ Because 303 patients contributed multiple encounters, all data partitions were defined at the patient level to prevent encounters from the same patient from appearing in both training and validation sets. Performance was evaluated using stratified, patient-grouped five-fold cross-validation. Within each training fold, 15% of the data were reserved for patient-grouped inner validation to determine the number of boosting rounds and decision thresholds and to estimate recalibration parameters.^28^ Class imbalance was addressed using class weights. Etiology was modeled as structural versus all other etiologies and as a three-class outcome. Incremental value was defined as the difference between the clinical-plus-EEG and clinical models in the area under the receiver operating characteristic curve (AUROC) and the area under the precision–recall curve (AUPRC).^29^

### Sources of incremental value and signal reduction

The contributions of EEG components to incremental value were assessed through retraining-based analyses of prespecified feature groups.^30^ Sufficiency was defined operationally as the incremental value obtained by adding a feature group alone to the clinical model, whereas necessity was defined as the change in AUROC after removing that group from the full EEG representation. Groups were defined by feature family, temporal summary statistic, spatial unit (whole-head mean or individual electrode), and individual feature. Progressively smaller feature sets comprising 3,944, 986, 232, and 58 features were also evaluated. The effect of reducing the EEG representation was further examined using electrode counts ranging from 16 to 2 and EEG data durations ranging from 10 to 900 seconds. The primary electrode-reduction analysis used 22 within-channel features, excluding seven connectivity and graph measures. These reductions were applied after full-array preprocessing and therefore assessed the information retained in the reduced representations rather than the performance of reduced-electrode or short-duration acquisition systems. Agreement between out-of-fold EEG-only predictions from individual 10-second epochs within a recording was quantified using the one-way random-effects, single-measure intraclass correlation coefficient (ICC[1]).^31^

### Sensitivity analyses

To assess the robustness of the findings to data partitioning and model choice, we repeated cross-validation using 20 random partitions, in addition to the five random seeds of the primary analysis, and repeated the analyses using random forests as a second tree-based learner.

Incremental value was also estimated from out-of-fold predictions without refitting within clinical subgroups defined by GCS, imaging findings, etiology, seizure history, and age.

### Statistical analysis

Continuous variables are summarized as median (interquartile range) and categorical variables as number (percentage). Between-group comparisons were performed using the Wilcoxon rank-sum test for continuous variables and the χ² or Fisher exact test for categorical variables, as appropriate. Model performance was estimated from out-of-fold predictions and averaged across five random seeds, each with a different cross-validation partition. Confidence intervals for model performance and incremental value were estimated from 1,000 bootstrap resamples at the patient level using the percentile method. Out-of-fold predictions were resampled without refitting the models, both models were evaluated in the same resampled patients, and estimates were averaged across the five seeds within each resample. A positive incremental value was considered statistically supported when its 95% confidence interval excluded zero. Analyses were performed in Python 3.12 (XGBoost 3.3.0, scikit-learn 1.9.0). Figure 2 summarizes the study design.

**Figure 2.**
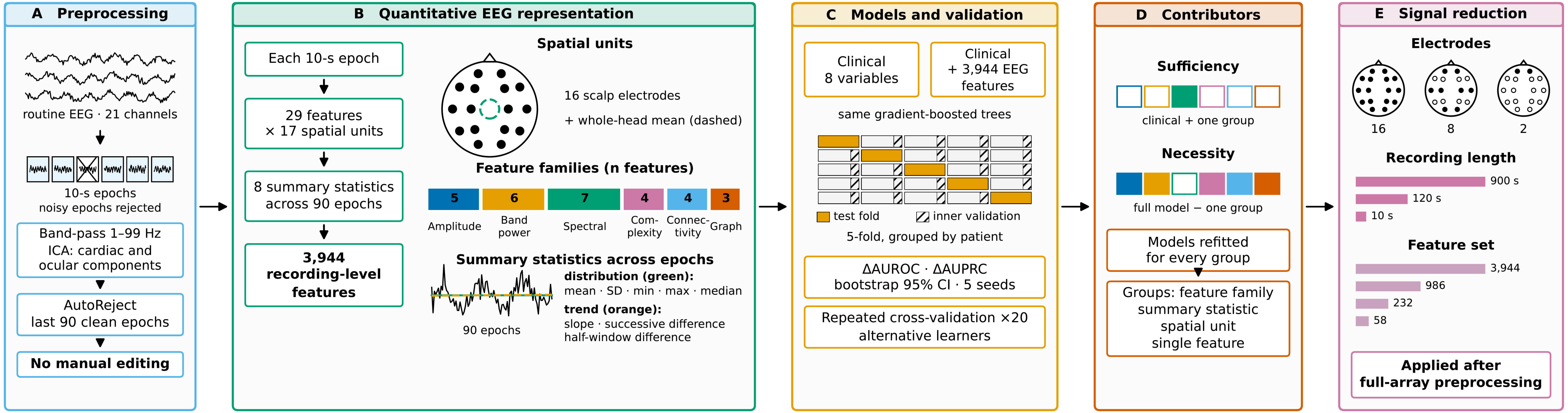
Overview of the automated EEG analysis and model evaluation framework. (A) Fully automated preprocessing of routine EEG recordings. (B) Derivation of 3,944 recording-level features (29 features × 17 spatial units × eight temporal summaries across up to 90 epochs). (C) Clinical and clinical-plus-EEG models, evaluated using identical patient-grouped five-fold cross-validation, with inner validation. (D) Retraining-based estimation of the sufficiency and necessity of individual EEG feature groups. (E) Evaluation of reduced EEG representations with fewer electrodes, shorter recording durations, and smaller feature sets. All reductions were applied after full-array preprocessing. Abbreviations: AUPRC, area under the precision–recall curve; AUROC, area under the receiver operating characteristic curve; CI, confidence interval; EEG, electroencephalography; ICA, independent component analysis; SD, standard deviation.

## RESULTS

### Cohort characteristics

The analytic cohort comprised 4,141 encounters in 3,743 patients. The median age was 59 years (IQR, 41–73), 55.0% of encounters involved male patients, the median GCS score at EEG acquisition was 15 (IQR, 13–15), and 39.0% had a history of seizure or epilepsy (Table 1).

**Table 1.** Clinical characteristics of emergency department encounters according to functional outcome at discharge.

| **Characteristic** | **Overall (n = 4,141)** | **CPC 1–2 (n = 3,687)** | **CPC 3–5 (n = 454)** | **P** |
|---|---|---|---|---|
| **Demographic and clinical characteristics** |  |  |  |  |
| Age (years) | 59 [41–73] | 57 [40–71] | 73 [60–80] | <0.001 |
| Younger than 18 years | 110 (2.7) | 103 (2.8) | 7 (1.5) | 0.158 |
| Male sex | 2,276 (55.0) | 2,058 (55.8) | 218 (48.0) | 0.002 |
| Glasgow Coma Scale total score at EEG | 15 [13–15] | 15 [14–15] | 9 [7–11] | <0.001 |
| Level of consciousness, ordinal 0–6 | 0 [0–2] | 0 [0–1] | 2 [2–3] | <0.001 |
| History of seizure or epilepsy | 1,616 (39.0) | 1,446 (39.2) | 170 (37.4) | 0.496 |
| Sedation at EEG | 200 (4.8) | 172 (4.7) | 28 (6.2) | 0.196 |
| Mechanical ventilation or tracheostomy at EEG | 43 (1.0) | 8 (0.2) | 35 (7.7) | <0.001 |
| Developmental disability | 8 (0.2) | 4 (0.1) | 4 (0.9) | 0.007 |
| **Comorbidity** |  |  |  |  |
| Chronic kidney disease | 287 (6.9) | 249 (6.8) | 38 (8.4) | 0.237 |
| Cerebrovascular disease | 1,220 (29.5) | 1,010 (27.4) | 210 (46.3) | <0.001 |
| Dementia | 707 (17.1) | 570 (15.5) | 137 (30.2) | <0.001 |
| Liver disease | 177 (4.3) | 166 (4.5) | 11 (2.4) | 0.052 |
| Substance use disorder | 304 (7.3) | 289 (7.8) | 15 (3.3) | <0.001 |
| **Etiology and imaging findings** |  |  |  |  |
| Etiological category |  |  |  | 0.201 |
| Diffuse or toxic–metabolic | 2,007 (48.5) | 1,778 (48.2) | 229 (50.4) |  |
| Seizure-related | 1,537 (37.1) | 1,385 (37.6) | 152 (33.5) |  |
| Structural | 597 (14.4) | 524 (14.2) | 73 (16.1) |  |
| Focal cortical lesion<sup>a</sup> | 1,153 (27.8) | 951 (25.8) | 202 (44.5) | <0.001 |
| Diffuse pathology<sup>a</sup> | 399 (9.6) | 276 (7.5) | 123 (27.1) | <0.001 |

Values are n (%) or median [IQR]. Analyses were encounter-based. P values were obtained using the Mann–Whitney U, χ², or Fisher exact test, as appropriate.
<sup>a</sup>Focal cortical lesion: cortical involvement with maximum diameter ≥2 cm; excludes infratentorial lesions. Diffuse pathology: moderate-to-severe white matter hyperintensity (Fazekas grade 2 or 3), moderate-to-severe diffuse cerebral atrophy (global cortical atrophy grade 2 or 3), or hydrocephalus on MRI. CPC, Cerebral Performance Category; EEG, electroencephalography; IQR, interquartile range; MRI, magnetic resonance imaging.

Patients younger than 18 years accounted for 110 encounters (2.7%). Etiology was diffuse/toxic-metabolic in 48.5% of encounters, seizure-related in 37.1%, and structural in 14.4%. The median hospital length of stay was 2 days (IQR, 1–8), and the median emergency department length of stay was 2 days (IQR, 1–2). Death or prolonged hospitalization occurred in 1,059 encounters (25.6%), including 64 in-hospital deaths, and 454 (11.0%) resulted in poor functional outcome at discharge. Compared with included encounters, excluded encounters were more frequently associated with mechanical ventilation or tracheostomy (11.8% vs. 1.0%) and poor functional outcome (20.3% vs. 11.0%; both P < 0.001; Table S1).

### Incremental prognostic value

Adding automated quantitative EEG analysis to baseline clinical variables improved discrimination for both prognostic outcomes (Table 2; Figure 3A–B). For death or prolonged hospitalization, AUROC increased from 0.716 to 0.748 (ΔAUROC, 0.032; 95% CI, 0.019–0.044), and AUPRC increased by 0.035 (95% CI, 0.012–0.057). For poor functional outcome, AUROC increased from 0.897 to 0.919 (ΔAUROC, 0.021; 95% CI, 0.013–0.029), and AUPRC increased by 0.075 (95% CI, 0.033–0.110). In separate fits of the same models using decision thresholds determined during inner validation, the clinical-plus-EEG model for poor functional outcome achieved a sensitivity of 0.889, specificity of 0.857, and negative predictive value of 0.984. After recalibration, the calibration slope was 0.98 (Table S2).

**Figure 3.**
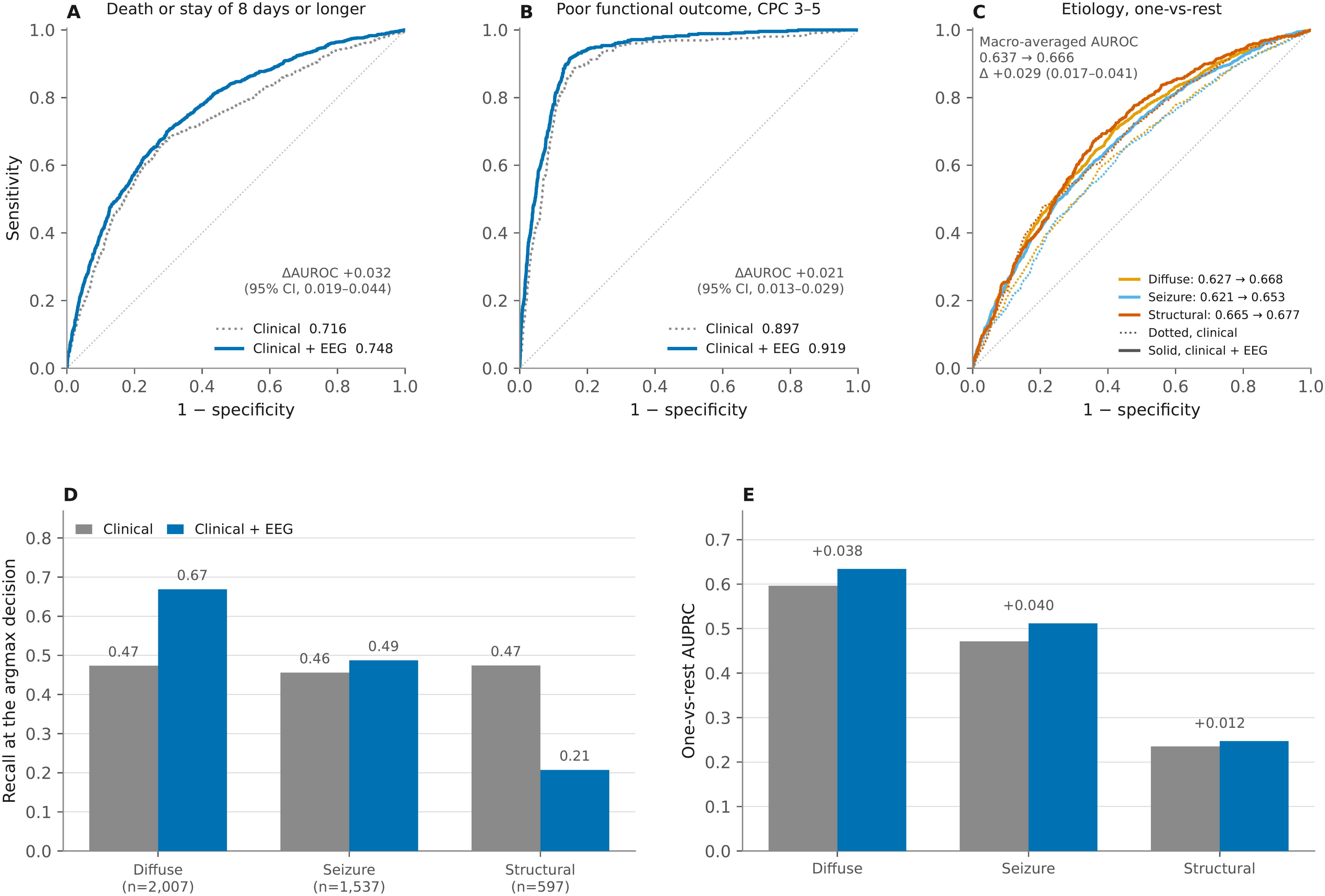
Prognostic and etiologic discrimination of models with and without quantitative EEG features. Receiver operating characteristic curves for (A) death or prolonged hospitalization (hospital length of stay ≥8 days) and (B) poor functional outcome (CPC 3–5), comparing models based on clinical variables alone (dotted lines) with those incorporating quantitative EEG features (solid lines). (C) One-vs-rest receiver operating characteristic curves for each etiologic class, with macro-averaged AUROC indicated. (D) Class-specific recall when encounters were assigned to the class with the highest predicted probability. (E) One-vs-rest AUPRC for each etiologic class. Curves use out-of-fold predictions averaged across five partitions; reported AUROCs are means of partition-specific AUROCs. Panels C–E show the three-class model, whereas Table 2 reports the model of structural versus all other etiologies. Abbreviations: AUROC, area under the receiver operating characteristic curve; AUPRC, area under the precision–recall curve; CI, confidence interval; CPC, Cerebral Performance Category; EEG, electroencephalography.

**Table 2.**
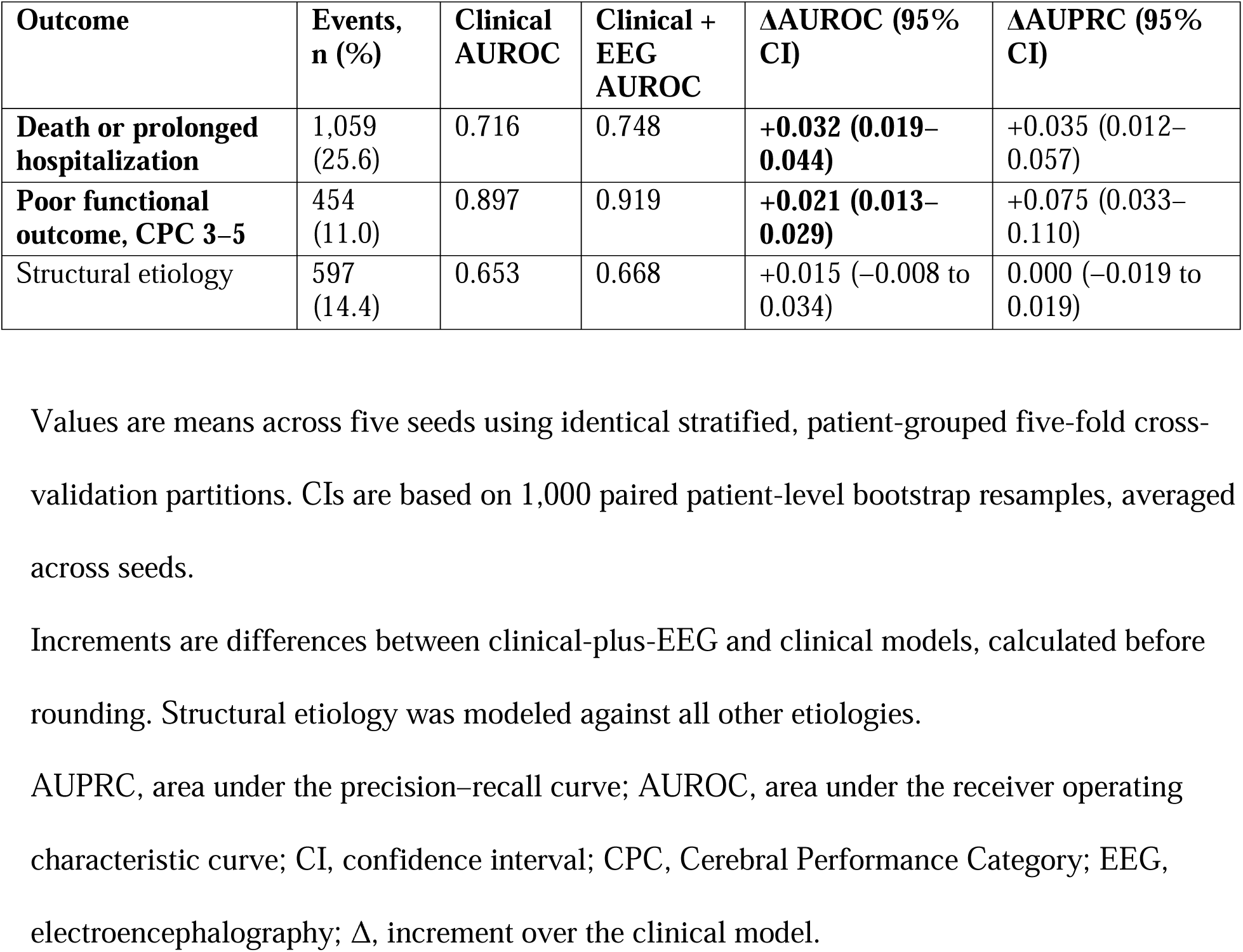
Incremental discriminative value of automated quantitative EEG analysis beyond baseline clinical variables.

| **Outcome** | **Events, n (%)** | **Clinical AUROC** | **Clinical + EEG AUROC** | **ΔAUROC (95% CI)** | **ΔAUPRC (95% CI)** |
|---|---|---|---|---|---|
| **Death or prolonged hospitalization** | 1,059 (25.6) | 0.716 | 0.748 | **+0.032 (0.019–0.044)** | +0.035 (0.012–0.057) |
| **Poor functional outcome, CPC 3–5** | 454 (11.0) | 0.897 | 0.919 | **+0.021 (0.013–0.029)** | +0.075 (0.033–0.110) |
| Structural etiology | 597 (14.4) | 0.653 | 0.668 | +0.015 (–0.008 to 0.034) | 0.000 (–0.019 to 0.019) |

Values are means across five seeds using identical stratified, patient-grouped five-fold cross-validation partitions. CIs are based on 1,000 paired patient-level bootstrap resamples, averaged across seeds.
Increments are differences between clinical-plus-EEG and clinical models, calculated before rounding. Structural etiology was modeled against all other etiologies.
AUPRC, area under the precision–recall curve; AUROC, area under the receiver operating characteristic curve; CI, confidence interval; CPC, Cerebral Performance Category; EEG, electroencephalography; Δ, increment over the clinical model.

### Incremental value for etiologic classification

In the primary binary model, adding EEG did not significantly improve discrimination of structural etiology (AUROC, 0.653 to 0.668; ΔAUROC, 0.015; 95% CI, −0.008 to 0.034). In the three-class model, macro-averaged AUROC increased from 0.637 to 0.666. However, when encounters were assigned to the class with the highest predicted probability, recall for structural etiology decreased from 0.474 to 0.207, while recall for diffuse/toxic-metabolic etiology increased from 0.473 to 0.669 (Figure 3C–E).

### Contributions of EEG components

When added individually to baseline clinical variables, the six feature families accounted for 19% to 96% of the prognostic increment obtained with the full EEG representation across the two prognostic outcomes, whereas removing any single family caused only small changes (Table S3; Figure S1). Individual features showed a similar pattern. Global, time-averaged features captured most of the increment. Joint removal of mean and median reduced incremental value for poor functional outcome (ΔAUROC, −0.005; 95% CI, −0.008 to −0.002). Whole-head mean features yielded a ΔAUROC of 0.020, compared with 0.021 for the full EEG representation, for poor functional outcome, and corresponding values of 0.026 and 0.032 for death or prolonged hospitalization. A reduced set of 58 whole-head features summarized by mean and median retained a ΔAUROC of 0.018 for poor functional outcome (Figure 4A).

**Figure 4.**
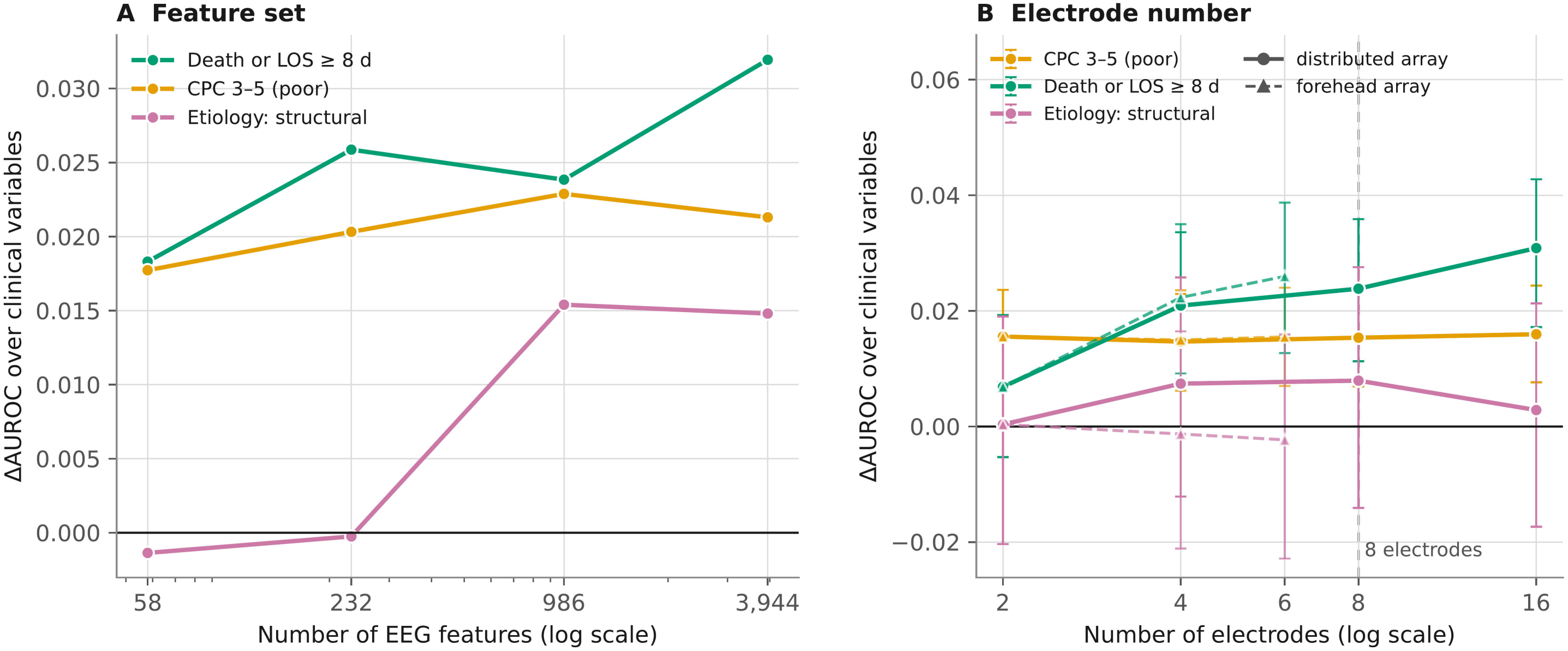
Retention of incremental prognostic value with reduced EEG feature sets and electrode configurations. (A) Feature sets progressively reduced from 3,944 recording-level features to 58 whole-head features summarized by mean and median. (B) Electrode arrays distributed over the head (solid lines) or confined to the forehead (dashed lines), using 22 within-channel features rather than the full 29-feature representation in Table 2. All electrode reductions were performed after full-array preprocessing. Error bars indicate patient-level bootstrap 95% confidence intervals. Abbreviations: ΔAUROC, difference in the area under the receiver operating characteristic curve between the clinical-plus-EEG and clinical models; CPC, Cerebral Performance Category; LOS, length of stay.

### Effects of electrode number and recording duration

Because the primary electrode-reduction analysis used 22 within-channel features, values with 16 electrodes differed from those of the full representation. For poor functional outcome, the ΔAUROC was 0.016 (95% CI, 0.008–0.024) with 16 electrodes, 0.015 (95% CI, 0.007–0.024) with 8 distributed electrodes, and 0.016 (95% CI, 0.008–0.024) with 2 forehead electrodes. For death or prolonged hospitalization, the corresponding ΔAUROC values were 0.031 (95% CI, 0.017–0.043) with 16 electrodes, 0.024 (95% CI, 0.011–0.036) with 8, and 0.007 (95% CI, −0.005 to 0.019) with 2 (Figure 4B; Table S4). EEG segments comprising 120 seconds of data retained 83% and 86% of the full-duration incremental value for poor functional outcome and death or prolonged hospitalization, respectively. For poor functional outcome, EEG-only predictions from single 10-second epochs showed high agreement within recordings (ICC[1], 0.821).

### Sensitivity analyses

Across 20 repetitions of the cross-validation, the increment was positive in every repetition for both prognostic outcomes (mean ΔAUROC values of 0.034 for death or prolonged hospitalization and 0.021 for poor functional outcome). With random forests, the increment was positive for death or prolonged hospitalization (ΔAUROC, 0.085; 95% CI, 0.066–0.105) and for poor functional outcome (ΔAUROC, 0.033; 95% CI, 0.022–0.044) (Table S5). The increment for poor functional outcome was positive in every clinical subgroup examined. For structural etiology, the increment was positive in 18 of 20 repetitions (mean ΔAUROC, 0.018). With random forests, the increment was larger (ΔAUROC, 0.059; 95% CI, 0.032–0.085), but the AUROC of the clinical-plus-EEG model was similar to that obtained with XGBoost (0.670 vs. 0.668), reflecting the lower AUROC of the random forest clinical model (0.611 vs. 0.653).

## DISCUSSION

This study yielded three principal findings. First, automated quantitative EEG analysis provided modest but consistent incremental prognostic value beyond baseline clinical variables for death or prolonged hospitalization and poor functional outcome. Second, the incremental value for etiologic classification was inconsistent across learners. Third, most of the incremental prognostic information was captured by global, time-averaged EEG features, without substantial dependence on any single feature family. Much of this information was retained when electrode number or EEG duration was reduced. These findings support the potential value of automated quantitative EEG analysis for prognostic assessment in an etiologically heterogeneous emergency department population and provide a rationale for prospective evaluation of simplified EEG acquisition and analysis.

EEG-based prognostication is established after cardiac arrest and incorporated into clinical guidelines,^32–34^ and specific EEG patterns have been associated with outcomes in critically ill patients.^35–37^ Machine learning has also been applied to the automated classification of clinical EEG recordings^38–40^ and the prediction of neurological outcomes using EEG data.^41–43^ However, evidence of incremental prognostic value beyond clinical predictors has been reported in etiologically defined populations, including comatose survivors of cardiac arrest.^44^ Studies of reduced-electrode EEG in patients with altered consciousness have primarily focused on preserving seizure detection.^11,12^ The present study extends this work by evaluating the additional prognostic information provided by automated quantitative EEG analysis in an etiologically heterogeneous emergency department population, characterizing its principal sources, and examining the extent to which this information is retained in simplified EEG representations.

The limited improvement in etiologic classification warrants caution when considering automated quantitative EEG analysis for etiologic triage in the emergency department. This finding is consistent with the limited etiologic yield of EEG reported in a pediatric emergency department cohort^15^ and with the observation that EEG abnormalities in encephalopathy often reflect the degree of cerebral dysfunction but are relatively nonspecific to its cause.^45,46^ One possible explanation is that the analyzed EEG features capture common electrophysiological manifestations of cerebral dysfunction across different etiologies, thereby providing prognostic information without necessarily distinguishing the underlying causes. This interpretation, however, was not directly tested. The inclusion of infratentorial lesions in the structural category may also have limited the utility of scalp EEG for identifying this etiology. The decline in recall for structural etiology despite improved macro-averaged AUROC further illustrates that, in an imbalanced multiclass setting, improved overall discrimination does not necessarily translate into more accurate identification of an individual class under a given decision rule.^47^ Although the random forest showed a larger increment for structural etiology, its clinical-plus-EEG AUROC was similar to that of XGBoost. Class-specific and absolute model performance should therefore be considered alongside incremental value.

The finding that removing any single feature family caused only small changes, while individual families provided incremental value, suggests substantial overlap in the prognostic information captured by different EEG measures. This overlap may reflect shared manifestations of cerebral dysfunction, including generalized slowing, spectral redistribution, and reduced complexity.^46^ Most of the incremental value was retained in 120-second segments, and EEG-only predictions from individual 10-second epochs showed high within-recording agreement. These findings suggest relative stability of prognostic estimates over the duration of the analyzed recordings.

The extent to which EEG could be simplified nevertheless differed by outcome. With two forehead electrodes, the increment was largely preserved for poor functional outcome but fell to approximately one-quarter of that obtained with 16 electrodes for death or prolonged hospitalization, with a confidence interval that included zero. Global, time-averaged features may therefore provide a parsimonious basis for prognostic assessment, although additional information from EEG reactivity, spatial asymmetry, or periodic activity may be relevant in other clinical settings.^48–50^

These findings have several potential implications for clinical practice. The fully automated pipeline requires no manual editing or expert annotation, facilitating standardized analysis of routine EEG recordings and evaluation in external cohorts. The incremental prognostic value observed despite the inclusion of GCS scores obtained at the time of EEG suggests that quantitative EEG may capture information not fully represented by the GCS score alone. The preservation of much of this increment with fewer electrodes or two-minute segments supports prospective evaluation of simplified acquisition protocols. However, these reductions were applied after full-array preprocessing, and equivalent performance with recordings acquired using reduced-electrode systems remains to be established. The high negative predictive value for poor functional outcome (0.984) suggests potential utility in identifying patients at lower risk. Whether adding EEG improves risk classification at clinically relevant decision thresholds requires further evaluation. Negative predictive value depends on outcome prevalence and, in isolation, does not establish the safety of decisions regarding patient disposition.

This study has several limitations. First, the retrospective, single-center design and restriction to patients selected for EEG limit the generalizability of the findings to the broader emergency department population with altered consciousness. External validation was not performed.

Excluded encounters more often involved severely ill patients, leading to their under-representation. Changes in clinical practice over the long recruitment period may also have introduced temporal heterogeneity. Second, etiology and outcomes were determined without blinded adjudication, and the etiologic assessment incorporated information obtained during hospitalization. This may have introduced bias into the reference classification. Third, the clinical comparator included a limited set of variables, and the incremental value of EEG may differ when more comprehensive clinical information is available. GCS was measured at the time of EEG rather than at triage, limiting direct extrapolation of the findings to initial emergency department assessment. Fourth, functional outcome was assessed at discharge rather than at a standardized follow-up time, and the composite outcome of death or prolonged hospitalization may have been influenced by factors other than neurological severity. Bootstrap confidence intervals were conditional on the out-of-fold predictions and did not fully account for variability arising from model refitting. Component-wise analyses and unadjusted between-group comparisons were exploratory; the latter did not account for repeated encounters within patients. Finally, electrode and recording-duration reductions were performed after full-array preprocessing and therefore reflect information retention within simplified EEG representations rather than the performance of simplified acquisition systems.

In conclusion, automated quantitative EEG analysis provided modest incremental prognostic value beyond baseline clinical variables in emergency department patients with altered consciousness, whereas incremental value for etiologic classification was inconsistent across learners. Most of this prognostic information was captured by global, time-averaged EEG features and retained in representations derived from fewer electrodes and shorter recording durations. These findings warrant prospective validation in external cohorts and evaluation of simplified point-of-care EEG systems for prognostic assessment.

## AUTHORSHIP STATEMENT

**Woo-Jin Lee:** Conceptualization; Methodology; Software; Formal analysis; Investigation; Data curation; Writing – original draft; Visualization; Supervision; Project administration; Funding acquisition. **Tae-Wook Jang:** Software; Formal analysis; Data curation. **Hyo-Jin Park:** Methodology; Investigation; Writing – original draft; Visualization. **Jae-So Cho:** Methodology; Validation; Resources; Writing – review & editing. **Joong-Hee Kim:** Conceptualization; Resources; Writing – review & editing. **Hyung Seok Kook:** Writing – review & editing. **Dong-Wan Kang:** Writing – review & editing. **Han Gil Jeong:** Writing – review & editing. **Yong Soo Kim:** Writing – review & editing. **Hunmin Kim:** Methodology; Validation; Resources; Writing – review & editing.

## DATA AVAILABILITY

The analysis code, including the EEG preprocessing and feature-extraction pipeline, the modelling and ablation scripts, and the scripts that generate every table and figure, is openly available at https://github.com/Taewook0312/emergency-eeg-cmd-preprocessing-analysis. The clinical and electroencephalographic data cannot be shared publicly. De-identified data supporting the findings are available from the corresponding authors on reasonable request, subject to approval by the institutional review board of Seoul National University Bundang Hospital and a data transfer agreement.

## ETHICS APPROVAL STATEMENT

The study was approved by the Institutional Review Board of Seoul National University Bundang Hospital (B-2511-1008-114).

## PATIENT CONSENT STATEMENT

The requirement for written informed consent was waived because of the retrospective study design and the use of de-identified data.

