## Supplemental Methods S1, S2, Supplemental Tables S1-S5, and Supplemental Figure S1 for "Incremental Prognostic Value of Automated Quantitative EEG in Emergency Department Patients With Altered Consciousness"

#### Contents

Supplementary Methods S1. Definitions of altered consciousness and etiology, and selection of clinical predictors

Supplementary Methods S2. EEG preprocessing, features and model configuration

Table S1. Characteristics of included and excluded encounters

Table S2. Discrimination, operating characteristics and calibration

Table S3. Sufficiency and necessity of EEG components

Table S4. Incremental value with fewer electrodes and shorter recordings

Table S5. Sensitivity analyses

Figure S1. Sufficiency and necessity of individual quantitative EEG features and electrodes

### Supplementary Methods

#### S1. Definitions of altered consciousness and etiology, and selection of clinical predictors

Altered consciousness. Eligibility was based on altered consciousness at presentation, as determined by the attending emergency physician. Consciousness at EEG was recorded using GCS and a seven-level scale (0–6: alert, near alert, confused, drowsy, deeply drowsy, semicomatose, comatose). Neither score determined eligibility; patients who had regained alertness remained eligible.

Imaging findings. Focal cortical lesions involved the cortex and measured ≥2 cm in maximum diameter; infratentorial lesions were not counted. Diffuse pathology comprised white matter hyperintensity (Fazekas grade 2 or 3), diffuse cerebral atrophy (global cortical atrophy grade 2 or 3), or hydrocephalus (ventricular enlargement disproportionate to sulcal widening) on MRI.

Etiology. Two physicians (W.-J.L. and J.-H.K.) reviewed records through hospital discharge, including imaging, laboratory findings and clinical follow-up, to determine the proximate cause of altered consciousness. For example, seizures arising from remote structural lesions were classified as seizure-related. Registry categories were grouped into three analytic classes (below); structural etiology comprised acute cerebrovascular disease and intracranial tumors.

Clinical predictor selection. Free-text complaints, discharge diagnoses, diagnostic codes, etiology, length of stay, Cerebral Performance Category (CPC) scores, lesion fields and emergency department disposition were excluded. Variables derived from or determined concurrently with outcomes were excluded to avoid information leakage.

##### Registry etiologies and analytic classes

| **Presumed cause (registry code)** | **Encounters, n** | **Analytic class** |
| --- | --- | --- |
| Seizure or epilepsy (2): provoked seizure within 24 hours of a significant metabolic or toxic cause; seizure associated with a structural lesion (remote symptomatic seizure) | 1,537 | Seizure-related |
| Cerebrovascular disease (7): ischemic stroke, transient ischemic attack, intracranial hemorrhage | 420 | Structural |
| Tumor (8): primary central nervous system tumor, brain metastasis, leptomeningeal seeding | 177 | Structural |
| Non-specific symptoms without a toxic, metabolic or structural cause (6): syncope including hypotension, vertigo or dizziness, headache, general weakness, psychogenic non-epileptic seizures and psychogenic movement disorders, lethargy or fatigue from a general medical condition, concussion | 1,137 | Diffuse/toxic-metabolic |
| Toxic or metabolic encephalopathy (3): hypoglycemic, hepatic, uremic, hyperglycemic (diabetic ketoacidosis, hyperosmolar hyperglycemic state), Wernicke, posterior reversible encephalopathy syndrome, electrolyte derangement (sodium, potassium, calcium, magnesium), hypercapnia or hypoxia, heat stroke | 371 | Diffuse/toxic-metabolic |
| Transient global amnesia (12) | 149 | Diffuse/toxic-metabolic |
| Meningoencephalitis (1): central nervous system infection, non-infectious encephalitis | 144 | Diffuse/toxic-metabolic |
| Acute deterioration of chronic central nervous system disease (9): dystonia, hydrocephalus, parkinsonism, dementia, delirium, multiple sclerosis or neuromyelitis optica | 118 | Diffuse/toxic-metabolic |
| Drugs and substances, and psychiatric conditions without a metabolic or organic cause (5): alcohol withdrawal, benzodiazepine, opioid or other intoxication, neuroleptic malignant syndrome, adverse drug effect, psychiatric conditions without a metabolic or organic central nervous system condition | 47 | Diffuse/toxic-metabolic |
| Unknown (11) | 17 | Diffuse/toxic-metabolic |
| Hypoxic–ischemic brain damage (4): cardiopulmonary resuscitation with brain damage | 11 | Diffuse/toxic-metabolic |
| Sleep disorder (13) | 7 | Diffuse/toxic-metabolic |
| Traumatic brain injury without an overt lesion (14) | 6 | Diffuse/toxic-metabolic |

Registry code 10 was not recorded among the 5,493 screened encounters.

#### S2. EEG preprocessing, features and model configuration

Preprocessing parameters were fixed before modeling; no manual editing was performed.

| **Step** | **Parameter** |
| --- | --- |
| Acquisition | Grass-Twin or Nicolet systems; 21 channels; 200 Hz; common average reference; international 10–20 system |
| Channels recorded | Fp1, F3, C3, P3, Fp2, F4, C4, P4, F7, T3, T5, O1, F8, T4, T6, O2, T1, T2, plus EKG, a bipolar EOG derivation and a photic trace |
| Recording length | Median 30 min (range 15–41 min) |
| Polarity | Sign inversion applied to all channels, correcting the export convention of the acquisition systems |
| Electrode naming | Older labels renamed to current usage: T3→T7, T4→T8, T5→P7, T6→P8 |
| First filter | Band-pass 1–99 Hz (MNE-Python default FIR design), applied before component analysis |
| Artifact components | Independent component analysis, 15 components. Cardiac components identified by correlation with the recorded EKG channel; ocular components by correlation with the EOG derivation. Identified components removed; no components removed by visual inspection |
| Montage | standard_1020; analysis restricted to the 16 standard scalp positions. T1 and T2 excluded as non-standard; EKG, EOG and photic channels excluded |
| Epoching | Non-overlapping, fixed length 10 s |
| Epoch rejection | AutoReject fitted separately to each recording; thresholds set by cross-validation; irreparable epochs discarded, locally contaminated channels within surviving epochs interpolated |
| Second filter | Band-pass 1–40 Hz, applied to the surviving epochs; features are defined over this range |
| Analysis window | Up to 90 surviving epochs from the end of the recording (up to 900 s of artifact-clean data). Recordings with fewer epochs contributed all available epochs; the shortfall was passed to the model as a mask. |

The analysis window was anchored at recording end, after electrode settling and activation procedures. Epoch order was preserved; rejection could extend the elapsed interval beyond 900 s.

EKG, electrocardiogram; EOG, electrooculogram; FIR, finite impulse response.

##### Quantitative EEG features

The 29 prespecified features covered six families and were computed per epoch for 17 spatial units (16 scalp channels and the whole-head mean).

| **Feature family** | **No. of features** | **Definition** |
| --- | --- | --- |
| Amplitude and distribution | 5 | Mean, standard deviation, skewness, kurtosis, root mean square |
| Band power | 6 | Mean power spectral density by Welch's method (256-sample FFT, 1–40 Hz) in delta 1–4, theta 4–8, alpha 8–13, beta 13–30, gamma 30–40 and sigma 12–15 Hz |
| Spectral summary and ratios | 7 | Peak alpha frequency (spectral maximum within 8–13 Hz); alpha-to-delta and theta-to-alpha power ratios; median frequency; 95% spectral edge frequency; frequency centroid; normalized spectral entropy. Computed on a 512-sample Welch spectrum over 1–40 Hz |
| Complexity | 4 | Sample entropy; multiscale entropy averaged over three scales (embedding 2, tolerance 0.15 SD); Lempel–Ziv complexity of the median-binarized signal, normalized; Higuchi fractal dimension |
| Connectivity | 4 | For each channel, the mean over all other channels of alpha-band (8–13 Hz) magnitude coherence, alpha-band imaginary coherence, Pearson cross-correlation, and mutual information from a 16-bin joint histogram |
| Graph | 3 | From the alpha-band coherence matrix, symmetrized and thresholded at the median of its non-zero weights: weighted clustering coefficient, weighted degree, and node local efficiency (computed on the inverse-weight distance graph) |

Eight temporal statistics summarized the 493 epoch-level measurements into 3,944 recording-level features: mean, standard deviation, minimum, maximum, median, slope over epoch index, mean absolute successive difference, and second-half minus first-half mean. The last three were order-dependent. Missing values were handled natively by the model.

##### Model configuration and validation

Model configuration. Both models used the prespecified configuration below without hyperparameter search. Boosting rounds, Youden-optimal thresholds and Platt recalibration were determined in inner validation only. For three-class etiology, the class with the highest predicted probability was assigned. Class imbalance was addressed by weighting rather than oversampling.

| **Component** | **Configuration** |
| --- | --- |
| Preprocessing | MNE-Python 1.12.1; AutoReject (Jas et al.) |
| Tree models | XGBoost 3.3.0 — histogram tree method, loss-guided growth, max_depth 0 with max_leaves 31, learning rate 0.05, L2 regularization 1.0, up to 300 boosting rounds with early stopping after 20 rounds without improvement on inner validation. Binary outcomes use the logistic objective; the three-class etiology model uses the softmax objective. Class imbalance is handled by per-sample weights, not by resampling |
| Recalibration | Platt scaling (logistic regression on the logit), fitted on inner-validation predictions only |
| Other | scikit-learn 1.9.0, NumPy 1.26.4, Python 3.12.3 |

Validation and uncertainty. Outer cross-validation used five outcome-stratified, patient-grouped folds; the 15% inner-validation split was also patient-grouped. Class weights were inversely proportional to training-class frequency. AUROC and AUPRC were calculated from out-of-fold predictions and averaged across five partitions. Increments were calculated before rounding. For percentile 95% CIs, 1,000 paired patient-level bootstrap resamples retained all encounters of sampled patients; models were not refitted, and estimates were averaged across seeds within each resample. Calibration was evaluated on out-of-fold predictions. Cross-validation was repeated with 20 additional partitions. ICC(1) was calculated across within-recording out-of-fold probabilities from an EEG-only model trained on 493 features per 10-second epoch using patient-grouped folds.

Protocol deviations. Gradient boosting was the primary learner, with random forests as a sensitivity analysis, rather than the protocol’s four learners (logistic regression, support vector machines, random forests and gradient boosting). Tree-based models accommodated high-dimensional, intercorrelated features on heterogeneous scales. The protocol specified hospitalization >10 days; the analysis used in-hospital death or hospitalization ≥8 days (the cohort’s 75th percentile).

### Supplementary Tables

#### Table S1. Characteristics of included and excluded encounters

##### A. Demographic and clinical characteristics

| **Characteristic** | **Screened (n = 5,493)** | **Included (n = 4,141)** | **Excluded (n = 1,352)** | **P value** |
| --- | --- | --- | --- | --- |
| Encounters, n | 5,493 | 4,141 | 1,352 |  |
| Unique patients, n | 4,884 | 3,743 | 1,301 |  |
| **Demographic and clinical characteristics** | | | | |
| Age, years | 59 [41–73] | 59 [41–73] | 59 [40–72] | 0.487 |
| Younger than 18 years | 156 (2.8) | 110 (2.7) | 46 (3.4) | 0.180 |
| Male sex | 3,013 (54.9) | 2,276 (55.0) | 737 (54.5) | 0.797 |
| Level of consciousness (ordinal 0–6) | 0 [0–2] | 0 [0–2] | 0 [0–2] | <0.001 |
| GCS total score at EEG | 15 [12–15] | 15 [13–15] | 15 [8–15] | <0.001 |
| Emergency department stay, days | 2 [1–2] | 2 [1–2] | 2 [1–2] | <0.001 |
| History of seizure or epilepsy | 2,066 (37.6) | 1,616 (39.0) | 450 (33.3) | <0.001 |
| Sedation at EEG | 281 (5.1) | 200 (4.8) | 81 (6.0) | 0.107 |
| Mechanical ventilation or tracheostomy at EEG | 203 (3.7) | 43 (1.0) | 160 (11.8) | <0.001 |
| Developmental disability | 10 (0.2) | 8 (0.2) | 2 (0.1) | 1.000 |
| **Comorbidities** | | | | |
| Chronic kidney disease | 362 (6.6) | 287 (6.9) | 75 (5.5) | 0.086 |
| Cerebrovascular disease | 1,582 (28.8) | 1,220 (29.5) | 362 (26.8) | 0.063 |
| Dementia | 911 (16.6) | 707 (17.1) | 204 (15.1) | 0.097 |
| Liver disease | 232 (4.2) | 177 (4.3) | 55 (4.1) | 0.803 |
| Substance use disorder | 393 (7.2) | 304 (7.3) | 89 (6.6) | 0.380 |

Values are n (%) or median [IQR]. One level-of-consciousness value and one hospital length-of-stay value were missing in the screened cohort. P values compare included and excluded encounters.

EEG, electroencephalography; GCS, Glasgow Coma Scale; IQR, interquartile range.

#### Table S1 (continued). Characteristics of included and excluded encounters

##### B. Etiology, imaging findings and outcomes

| **Characteristic** | **Screened (n = 5,493)** | **Included (n = 4,141)** | **Excluded (n = 1,352)** | **P value** |
| --- | --- | --- | --- | --- |
| **Etiology, imaging findings and outcomes** | | | | |
| Etiologic category |  |  |  | 0.002 |
| Diffuse/toxic-metabolic | 2,728 (49.7) | 2,007 (48.5) | 721 (53.3) |  |
| Seizure-related | 1,971 (35.9) | 1,537 (37.1) | 434 (32.1) |  |
| Structural | 794 (14.5) | 597 (14.4) | 197 (14.6) |  |
| Lesion present | 1,910 (34.8) | 1,487 (35.9) | 423 (31.3) | 0.002 |
| Focal cortical lesion | 1,442 (26.3) | 1,153 (27.8) | 289 (21.4) | <0.001 |
| Diffuse pathology | 544 (9.9) | 399 (9.6) | 145 (10.7) | 0.266 |
| Right frontal | 592 (10.8) | 485 (11.7) | 107 (7.9) | <0.001 |
| Right temporal | 420 (7.6) | 341 (8.2) | 79 (5.8) | 0.005 |
| Right parietal | 391 (7.1) | 323 (7.8) | 68 (5.0) | <0.001 |
| Right occipital | 162 (2.9) | 126 (3.0) | 36 (2.7) | 0.532 |
| Left frontal | 534 (9.7) | 432 (10.4) | 102 (7.5) | 0.002 |
| Left temporal | 351 (6.4) | 280 (6.8) | 71 (5.3) | 0.056 |
| Left parietal | 326 (5.9) | 268 (6.5) | 58 (4.3) | 0.004 |
| Left occipital | 129 (2.3) | 101 (2.4) | 28 (2.1) | 0.501 |
| Poor functional outcome (CPC 3–5) | 728 (13.3) | 454 (11.0) | 274 (20.3) | <0.001 |
| CPC category |  |  |  | <0.001 |
| CPC 1 | 4,612 (84.0) | 3,570 (86.2) | 1,042 (77.1) |  |
| CPC 2 | 153 (2.8) | 117 (2.8) | 36 (2.7) |  |
| CPC 3 | 467 (8.5) | 330 (8.0) | 137 (10.1) |  |
| CPC 4 | 134 (2.4) | 60 (1.4) | 74 (5.5) |  |
| CPC 5 | 127 (2.3) | 64 (1.5) | 63 (4.7) |  |
| Hospital length of stay, days | 2 [1–8] | 2 [1–8] | 3 [1–10] | <0.001 |
| Hospital length of stay, categories |  |  |  | <0.001 |
| ≤1 day | 1,757 (32.0) | 1,409 (34.0) | 348 (25.8) |  |
| 2–3 days | 1,470 (26.8) | 1,082 (26.1) | 388 (28.7) |  |
| 4–10 days | 1,215 (22.1) | 919 (22.2) | 296 (21.9) |  |
| 11–20 days | 591 (10.8) | 439 (10.6) | 152 (11.3) |  |
| >20 days | 459 (8.4) | 292 (7.1) | 167 (12.4) |  |

P values compare included and excluded encounters. Lesion locations may overlap; 13 included encounters with lesions met neither the focal cortical lesion nor diffuse pathology definition. CPC, Cerebral Performance Category.

#### Table S2. Discrimination, operating characteristics and calibration.

##### A. Discrimination and calibration

| **Outcome (prevalence)** | **Model** | **AUROC, mean ± SD (95% CI)** | **AUPRC, mean ± SD** | **Calibration slope, after (before)** |
| --- | --- | --- | --- | --- |
| Poor functional outcome (11.0%) | Clinical | 0.897 ± 0.003 (0.884–0.910) | 0.473 ± 0.009 | 0.92 (0.67) |
|  | Clinical + EEG | 0.919 ± 0.003 (0.907–0.929) | 0.548 ± 0.009 | 0.98 (0.72) |
| Death or prolonged hospitalization (25.6%) | Clinical | 0.716 ± 0.009 (0.699–0.735) | 0.469 ± 0.012 | 0.98 (0.92) |
|  | Clinical + EEG | 0.748 ± 0.001 (0.732–0.765) | 0.504 ± 0.004 | 0.97 (0.69) |
| Structural etiology (14.4%) | Clinical | 0.653 ± 0.004 (0.633–0.675) | 0.232 ± 0.005 | 0.90 (0.47) |
|  | Clinical + EEG | 0.668 ± 0.006 (0.647–0.687) | 0.232 ± 0.002 | 0.92 (0.50) |

##### B. Operating characteristics

| **Outcome (prevalence)** | **Model** | **Sensitivity** | **Specificity** | **PPV** | **NPV** | **F1 score** |
| --- | --- | --- | --- | --- | --- | --- |
| Poor functional outcome (11.0%) | Clinical | 0.856 ± 0.034 | 0.836 ± 0.029 | 0.395 ± 0.029 | 0.979 ± 0.004 | 0.540 ± 0.023 |
|  | Clinical + EEG | 0.889 ± 0.011 | 0.857 ± 0.006 | 0.433 ± 0.008 | 0.984 ± 0.001 | 0.582 ± 0.007 |
| Death or prolonged hospitalization (25.6%) | Clinical | 0.627 ± 0.017 | 0.735 ± 0.017 | 0.449 ± 0.011 | 0.852 ± 0.004 | 0.523 ± 0.005 |
|  | Clinical + EEG | 0.676 ± 0.032 | 0.700 ± 0.034 | 0.438 ± 0.017 | 0.863 ± 0.006 | 0.530 ± 0.004 |
| Structural etiology (14.4%) | Clinical | 0.569 ± 0.125 | 0.634 ± 0.119 | 0.214 ± 0.021 | 0.899 ± 0.009 | 0.304 ± 0.002 |
|  | Clinical + EEG | 0.631 ± 0.050 | 0.608 ± 0.052 | 0.215 ± 0.010 | 0.908 ± 0.004 | 0.320 ± 0.006 |

Values are mean ± SD across five seeds unless otherwise indicated. AUROC and AUPRC are from Table 2; AUROC CIs use patient-level bootstrap resampling. Calibration slopes (five-seed means) and operating characteristics are from separate fits of the same models, with thresholds and recalibration determined in inner validation.

AUPRC, area under the precision–recall curve; AUROC, area under the receiver operating characteristic curve; CI, confidence interval; EEG, electroencephalography; NPV, negative predictive value; PPV, positive predictive value; SD, standard deviation.

#### Table S3. Sufficiency and necessity of EEG components by feature family, summary statistic and spatial unit.

##### A. Sufficiency: increment over the clinical model

| **Feature group** | **Death or prolonged hospitalization** | **Poor functional outcome** | **Structural etiology** |
| --- | --- | --- | --- |
| **Feature family** | | | |
| Band power | **+0.020 (0.007–0.032)** | **+0.014 (0.006–0.023)** | −0.001 (−0.020 to 0.017) |
| Spectral summary | **+0.029 (0.016–0.041)** | **+0.018 (0.010–0.026)** | +0.006 (−0.014 to 0.025) |
| Connectivity | **+0.023 (0.011–0.035)** | **+0.021 (0.012–0.029)** | −0.002 (−0.023 to 0.018) |
| Graph | +0.006 (−0.006 to 0.018) | **+0.017 (0.009–0.026)** | +0.003 (−0.018 to 0.022) |
| Amplitude/statistical | **+0.014 (0.002–0.026)** | **+0.010 (0.002–0.018)** | −0.000 (−0.020 to 0.018) |
| Complexity | **+0.019 (0.005–0.031)** | +0.006 (−0.001 to 0.014) | −0.004 (−0.026 to 0.015) |
| **Summary statistic across epochs** | | | |
| Central summaries (mean, median) | **+0.024 (0.010–0.036)** | **+0.023 (0.015–0.031)** | +0.015 (−0.006 to 0.034) |
| Dispersion (SD, minimum, maximum) | **+0.029 (0.016–0.041)** | **+0.021 (0.013–0.029)** | +0.005 (−0.016 to 0.025) |
| Order-dependent (slope, successive difference, half-window difference) | **+0.026 (0.014–0.038)** | **+0.011 (0.003–0.019)** | +0.013 (−0.009 to 0.033) |
| **Spatial unit** | | | |
| Whole-head summary only | **+0.026 (0.013–0.037)** | **+0.020 (0.012–0.028)** | −0.000 (−0.022 to 0.019) |
| 16 channels only | **+0.030 (0.016–0.042)** | **+0.021 (0.012–0.029)** | +0.013 (−0.010 to 0.033) |
| **Spatial unit, by region** | | | |
| Frontal (Fp1, Fp2, F3, F4, F7, F8) | **+0.030 (0.017–0.041)** | **+0.023 (0.014–0.031)** | +0.003 (−0.017 to 0.021) |
| Temporal (T7, T8) | **+0.028 (0.016–0.040)** | **+0.020 (0.012–0.028)** | +0.005 (−0.016 to 0.024) |
| Central (C3, C4) | **+0.026 (0.013–0.037)** | **+0.016 (0.008–0.024)** | +0.012 (−0.008 to 0.032) |
| Parietal (P3, P4, P7, P8) | **+0.029 (0.016–0.041)** | **+0.019 (0.010–0.027)** | +0.002 (−0.020 to 0.022) |
| Occipital (O1, O2) | **+0.023 (0.010–0.035)** | **+0.020 (0.012–0.028)** | +0.007 (−0.016 to 0.027) |

Values are ΔAUROC (95% CI) after adding the specified group alone to the clinical model. Mean and median were evaluated jointly.

AUROC, area under the receiver operating characteristic curve; CI, confidence interval; SD, standard deviation.

#### Table S3 (continued). Sufficiency and necessity of EEG components

##### B. Necessity: change after removal from the full representation

| **Feature group** | **Death or prolonged hospitalization** | **Poor functional outcome** | **Structural etiology** |
| --- | --- | --- | --- |
| **Feature family** | | | |
| Band power | −0.001 (−0.004 to 0.002) | −0.000 (−0.002 to 0.001) | +0.002 (−0.004 to 0.007) |
| Spectral summary | −0.002 (−0.006 to 0.002) | −0.001 (−0.003 to 0.002) | −0.002 (−0.009 to 0.004) |
| Connectivity | −0.002 (−0.006 to 0.001) | **−0.003 (−0.006 to −0.001)** | −0.002 (−0.009 to 0.004) |
| Graph | −0.002 (−0.005 to 0.002) | −0.000 (−0.002 to 0.002) | −0.001 (−0.008 to 0.006) |
| Amplitude/statistical | +0.001 (−0.002 to 0.005) | +0.000 (−0.002 to 0.002) | +0.001 (−0.006 to 0.008) |
| Complexity | −0.002 (−0.004 to 0.001) | −0.001 (−0.002 to 0.001) | −0.003 (−0.008 to 0.003) |
| **Summary statistic across epochs** | | | |
| Central summaries (mean, median) | −0.002 (−0.005 to 0.002) | **−0.005 (−0.008 to −0.002)** | **−0.010 (−0.016 to −0.004)** |
| Dispersion (SD, minimum, maximum) | **−0.004 (−0.008 to −0.000)** | −0.001 (−0.003 to 0.001) | **+0.007 (0.000–0.013)** |
| Order-dependent (slope, successive difference, half-window difference) | +0.001 (−0.004 to 0.005) | +0.001 (−0.002 to 0.003) | −0.001 (−0.008 to 0.008) |
| **Spatial unit** | | | |
| Whole-head summary only | −0.002 (−0.005 to 0.000) | −0.000 (−0.002 to 0.002) | −0.001 (−0.006 to 0.003) |
| 16 channels only | −0.006 (−0.012 to 0.000) | −0.001 (−0.005 to 0.003) | **−0.015 (−0.028 to −0.002)** |
| **Spatial unit, by region** | | | |
| Frontal (Fp1, Fp2, F3, F4, F7, F8) | −0.002 (−0.006 to 0.002) | −0.003 (−0.005 to 0.000) | −0.001 (−0.008 to 0.006) |
| Temporal (T7, T8) | −0.000 (−0.003 to 0.003) | −0.001 (−0.003 to 0.001) | −0.005 (−0.012 to 0.000) |
| Central (C3, C4) | −0.002 (−0.005 to 0.001) | +0.000 (−0.002 to 0.002) | +0.002 (−0.004 to 0.008) |
| Parietal (P3, P4, P7, P8) | −0.003 (−0.006 to 0.001) | −0.001 (−0.003 to 0.002) | −0.001 (−0.007 to 0.005) |
| Occipital (O1, O2) | +0.001 (−0.002 to 0.004) | +0.001 (−0.001 to 0.003) | −0.000 (−0.006 to 0.006) |

Values are changes in AUROC (95% CI) after removal of the specified group from the full representation; negative values indicate reduced discrimination. Mean and median were removed jointly. Bold indicates a CI excluding zero before rounding.

AUROC, area under the receiver operating characteristic curve; CI, confidence interval; SD, standard deviation.

#### Table S4. Incremental value with fewer electrodes and shorter recordings.

##### A. Electrode number

**Poor functional outcome; Clinical AUROC: 0.897**

| **Electrode configuration** | **22 within-channel features** | **29 features** | **Whole-head only (22 features)** |
| --- | --- | --- | --- |
| 16 (full analyzed array) | +0.016 (0.008–0.024) (100%) | +0.021 (0.013–0.029) (132%) | +0.015 (0.007–0.024) (96%) |
| 8, distributed | +0.015 (0.007–0.024) (96%) | +0.022 (0.014–0.030) (140%) | +0.014 (0.005–0.022) (85%) |
| 4, distributed | +0.015 (0.007–0.023) (92%) | +0.023 (0.014–0.031) (141%) | +0.013 (0.006–0.021) (83%) |
| 6, frontal | +0.015 (0.007–0.024) (97%) | +0.021 (0.012–0.029) (130%) | +0.016 (0.008–0.024) (100%) |
| 4, frontal lateral | +0.015 (0.006–0.024) (94%) | +0.021 (0.013–0.030) (133%) | +0.014 (0.007–0.022) (89%) |
| 4, frontal medial | +0.016 (0.008–0.024) (100%) | +0.019 (0.010–0.027) (117%) | +0.015 (0.007–0.022) (91%) |
| 2, forehead | +0.016 (0.008–0.024) (98%) | +0.018 (0.010–0.027) (114%) | +0.014 (0.006–0.021) (85%) |

**Death or prolonged hospitalization; Clinical AUROC: 0.716**

| **Electrode configuration** | **22 within-channel features** | **29 features** | **Whole-head only (22 features)** |
| --- | --- | --- | --- |
| 16 (full analyzed array) | +0.031 (0.017–0.043) (100%) | +0.032 (0.019–0.044) (103%) | +0.020 (0.008–0.032) (66%) |
| 8, distributed | +0.024 (0.011–0.036) (77%) | +0.027 (0.014–0.039) (87%) | +0.023 (0.011–0.035) (75%) |
| 4, distributed | +0.021 (0.008–0.034) (68%) | +0.026 (0.013–0.037) (83%) | +0.022 (0.009–0.034) (70%) |
| 6, frontal | +0.026 (0.013–0.039) (84%) | +0.030 (0.017–0.041) (97%) | +0.016 (0.004–0.028) (53%) |
| 4, frontal lateral | +0.022 (0.009–0.035) (72%) | +0.029 (0.017–0.041) (94%) | +0.013 (0.001–0.025) (43%) |
| 4, frontal medial | +0.014 (0.002–0.026) (46%) | +0.020 (0.007–0.031) (64%) | +0.012 (−0.001 to 0.024) (38%) |
| 2, forehead | +0.007 (−0.005 to 0.019) (22%) | +0.018 (0.005–0.029) (57%) | +0.007 (−0.006 to 0.019) (23%) |

**Structural etiology; Clinical AUROC: 0.653**

| **Electrode configuration** | **22 within-channel features** | **29 features** | **Whole-head only (22 features)** |
| --- | --- | --- | --- |
| 16 (full analyzed array) | +0.003 (−0.017 to 0.021) | +0.015 (−0.008 to 0.034) | −0.002 (−0.022 to 0.017) |
| 8, distributed | +0.008 (−0.014 to 0.028) | +0.019 (−0.003 to 0.039) | −0.006 (−0.026 to 0.013) |
| 4, distributed | +0.007 (−0.012 to 0.026) | +0.009 (−0.013 to 0.029) | −0.006 (−0.026 to 0.012) |
| 6, frontal | −0.002 (−0.023 to 0.016) | +0.005 (−0.016 to 0.023) | −0.005 (−0.025 to 0.013) |
| 4, frontal lateral | −0.001 (−0.021 to 0.016) | +0.002 (−0.019 to 0.020) | −0.003 (−0.023 to 0.016) |
| 4, frontal medial | +0.002 (−0.019 to 0.022) | +0.009 (−0.012 to 0.028) | +0.006 (−0.015 to 0.024) |
| 2, forehead | +0.000 (−0.020 to 0.019) | +0.004 (−0.017 to 0.023) | −0.001 (−0.023 to 0.017) |

Values are ΔAUROC (95% CI); prognostic percentages are relative to the 16-electrode, 22-feature model. Whole-head means were recomputed using retained electrodes. Distributed: Fp1, Fp2, C3, C4, T7, T8, O1, O2 (8); Fp1, Fp2, T7, T8 (4). Frontal: Fp1, Fp2, F3, F4, F7, F8 (6); Fp1, Fp2, F7, F8 (4 lateral); Fp1, Fp2, F3, F4 (4 medial); Fp1, Fp2 (2). Reductions followed full-array preprocessing.

#### Table S4 (continued). Reduced EEG representations

##### B. EEG data duration

| **Duration** | **Poor functional outcome Clinical AUROC: 0.897** | **Death or prolonged hospitalization Clinical AUROC: 0.716** | **Structural etiology Clinical AUROC: 0.653** |
| --- | --- | --- | --- |
| 10 s | +0.012 (0.003–0.020) (55%) | +0.016 (0.003–0.028) (49%) | +0.005 (−0.017 to 0.023) |
| 20 s | +0.011 (0.003–0.019) (51%) | +0.011 (−0.002 to 0.022) (34%) | +0.004 (−0.018 to 0.023) |
| 30 s | +0.013 (0.004–0.021) (59%) | +0.022 (0.009–0.033) (68%) | −0.000 (−0.021 to 0.019) |
| 60 s | +0.013 (0.004–0.022) (62%) | +0.025 (0.011–0.037) (79%) | +0.010 (−0.011 to 0.029) |
| 120 s | +0.018 (0.010–0.026) (83%) | +0.027 (0.014–0.039) (86%) | +0.008 (−0.014 to 0.027) |
| 300 s | +0.017 (0.008–0.025) (79%) | +0.028 (0.014–0.040) (86%) | +0.009 (−0.013 to 0.029) |
| 450 s | +0.020 (0.012–0.029) (95%) | +0.030 (0.017–0.042) (94%) | +0.005 (−0.017 to 0.026) |
| 900 s | +0.021 (0.013–0.029) (100%) | +0.032 (0.019–0.044) (100%) | +0.015 (−0.008 to 0.034) |

Values are ΔAUROC (95% CI); prognostic percentages are relative to 900 s. Duration refers to retained EEG data, not necessarily contiguous.

##### C. Agreement between predictions from single epochs within a recording

| **Measure** | **Poor functional outcome (454 events)** |
| --- | --- |
| ICC(1) | 0.821 |
| Within-recording SD | 0.090 |
| Majority agreement | 87.8% |
| Cohen κ, two random epochs | 0.645 |
| AUROC, single epoch | 0.843 |
| AUROC, mean of 90 epochs | 0.868 |

ICC(1), one-way random-effects, single-measure intraclass correlation coefficient; AUROC, area under the receiver operating characteristic curve; CI, confidence interval; CPC, Cerebral Performance Category; EEG, electroencephalography; SD, standard deviation.

#### Table S5. Sensitivity analyses.

##### A. Alternative tree-based learner

| **Outcome (events)** | **Learner** | **Clinical AUROC** | **Clinical + EEG AUROC** | **ΔAUROC (95% CI)** | **ΔAUPRC (95% CI)** |
| --- | --- | --- | --- | --- | --- |
| Poor functional outcome (454) | XGBoost (primary) | 0.897 | 0.919 | +0.021 (+0.013 to +0.029) | +0.075 (+0.033 to +0.110) |
|  | Random forest | 0.883 | 0.916 | +0.033 (+0.022 to +0.044) | +0.103 (+0.062 to +0.145) |
| Death or prolonged hospitalization (1,059) | XGBoost (primary) | 0.716 | 0.748 | +0.032 (+0.019 to +0.044) | +0.035 (+0.012 to +0.057) |
|  | Random forest | 0.661 | 0.745 | +0.085 (+0.066 to +0.105) | +0.081 (+0.051 to +0.110) |
| Structural etiology (597) | XGBoost (primary) | 0.653 | 0.668 | +0.015 (-0.008 to +0.034) | -0.000 (-0.019 to +0.019) |
|  | Random forest | 0.611 | 0.670 | +0.059 (+0.032 to +0.085) | +0.035 (+0.010 to +0.061) |

##### B. Repeated cross-validation

| **Outcome** | **Clinical AUROC** | **Clinical + EEG AUROC** | **ΔAUROC, mean ± SD (2.5th–97.5th percentile)** | **Positive increments, n/N** |
| --- | --- | --- | --- | --- |
| Death or prolonged hospitalization | 0.714 ± 0.005 | 0.748 ± 0.004 | +0.034 ± 0.006 (+0.024 to +0.044) | 20/20 |
| Poor functional outcome | 0.898 ± 0.004 | 0.919 ± 0.004 | +0.021 ± 0.007 (+0.011 to +0.036) | 20/20 |
| Structural etiology | 0.648 ± 0.008 | 0.666 ± 0.009 | +0.018 ± 0.013 (-0.002 to +0.045) | 18/20 |

Panel B percentiles describe variation across 20 additional patient-grouped partitions, not a CI.

AUPRC, area under the precision–recall curve; AUROC, area under the receiver operating characteristic curve; CI, confidence interval; EEG, electroencephalography; SD, standard deviation.

#### Table S5 (continued). Sensitivity analyses

##### C. Clinical subgroups

| **Subgroup** | **Encounters, n (events by outcome)** | **Death or prolonged hospitalization Clinical → clinical + EEG; ΔAUROC (95% CI)** | **Poor functional outcome Clinical → clinical + EEG; ΔAUROC (95% CI)** | **Structural etiology Clinical → clinical + EEG; ΔAUROC (95% CI)** |
| --- | --- | --- | --- | --- |
| **Glasgow Coma Scale at EEG** | | | | |
| 15 | 2,626 (366/17/372) | **0.551 → 0.637; +0.086 (+0.053 to +0.118)** | **0.475 → 0.642; +0.167 (+0.045 to +0.269)** | 0.674 → 0.681; +0.007 (−0.019 to +0.030) |
| 13–14 | 526 (173/22/83) | **0.508 → 0.604; +0.096 (+0.039 to +0.151)** | 0.611 → 0.646; +0.035 (−0.061 to +0.121) | 0.597 → 0.649; +0.052 (−0.002 to +0.106) |
| 9–12 | 495 (253/190/78) | **0.528 → 0.609; +0.081 (+0.031 to +0.136)** | 0.566 → 0.617; +0.051 (−0.006 to +0.109) | 0.633 → 0.615; -0.018 (−0.085 to +0.049) |
| ≤8 | 494 (267/225/64) | **0.561 → 0.620; +0.059 (+0.003 to +0.116)** | **0.623 → 0.702; +0.079 (+0.025 to +0.136)** | 0.640 → 0.660; +0.020 (−0.047 to +0.083) |
| **Imaging** | | | | |
| No focal cortical lesion or diffuse pathology | 2,667 (542/160/246) | **0.725 → 0.764; +0.039 (+0.022 to +0.056)** | **0.888 → 0.917; +0.030 (+0.015 to +0.043)** | 0.722 → 0.721; -0.001 (−0.030 to +0.028) |
| Focal cortical lesion | 1,153 (390/202/310) | 0.663 → 0.673; +0.010 (−0.012 to +0.032) | **0.885 → 0.904; +0.018 (+0.005 to +0.032)** | 0.530 → 0.527; -0.003 (−0.040 to +0.030) |
| Diffuse pathology only | 321 (127/92/41) | 0.664 → 0.693; +0.029 (−0.015 to +0.069) | 0.864 → 0.880; +0.016 (−0.013 to +0.044) | **0.625 → 0.528; -0.097 (−0.196 to −0.006)** |
| **Etiology** | | | | |
| Diffuse or toxic–metabolic | 2,007 (604/229) | **0.708 → 0.755; +0.047 (+0.030 to +0.065)** | **0.884 → 0.909; +0.025 (+0.013 to +0.037)** | — |
| Seizure-related | 1,537 (217/152) | 0.755 → 0.779; +0.024 (−0.003 to +0.046) | **0.928 → 0.945; +0.017 (+0.004 to +0.029)** | — |
| Structural | 597 (238/73) | 0.673 → 0.682; +0.009 (−0.023 to +0.040) | 0.859 → 0.884; +0.025 (−0.001 to +0.051) | — |
| **History of seizure or epilepsy** | | | | |
| No | 2,525 (766/284/438) | **0.708 → 0.750; +0.042 (+0.026 to +0.057)** | **0.884 → 0.909; +0.025 (+0.014 to +0.037)** | 0.658 → 0.676; +0.019 (−0.009 to +0.042) |
| Yes | 1,616 (293/170/159) | 0.723 → 0.744; +0.021 (−0.003 to +0.044) | **0.917 → 0.934; +0.017 (+0.004 to +0.029)** | 0.631 → 0.641; +0.010 (−0.029 to +0.051) |
| **Age** | | | | |
| <65 years | 2,470 (504/152/302) | **0.693 → 0.728; +0.035 (+0.014 to +0.056)** | **0.901 → 0.927; +0.026 (+0.010 to +0.042)** | 0.663 → 0.688; +0.025 (−0.008 to +0.053) |
| ≥65 years | 1,671 (555/302/295) | **0.707 → 0.738; +0.031 (+0.013 to +0.049)** | **0.862 → 0.885; +0.023 (+0.010 to +0.037)** | 0.623 → 0.619; -0.004 (−0.038 to +0.028) |

Subgroup results use out-of-fold predictions without refitting. Event counts follow the outcome-column order. Structural etiology was not evaluated within etiologic subgroups (—). Bold indicates a CI excluding zero.

AUROC, area under the receiver operating characteristic curve; CI, confidence interval; EEG, electroencephalography.

### Supplementary Figures

#### Figure S1. Sufficiency and necessity of individual quantitative EEG features and electrodes.

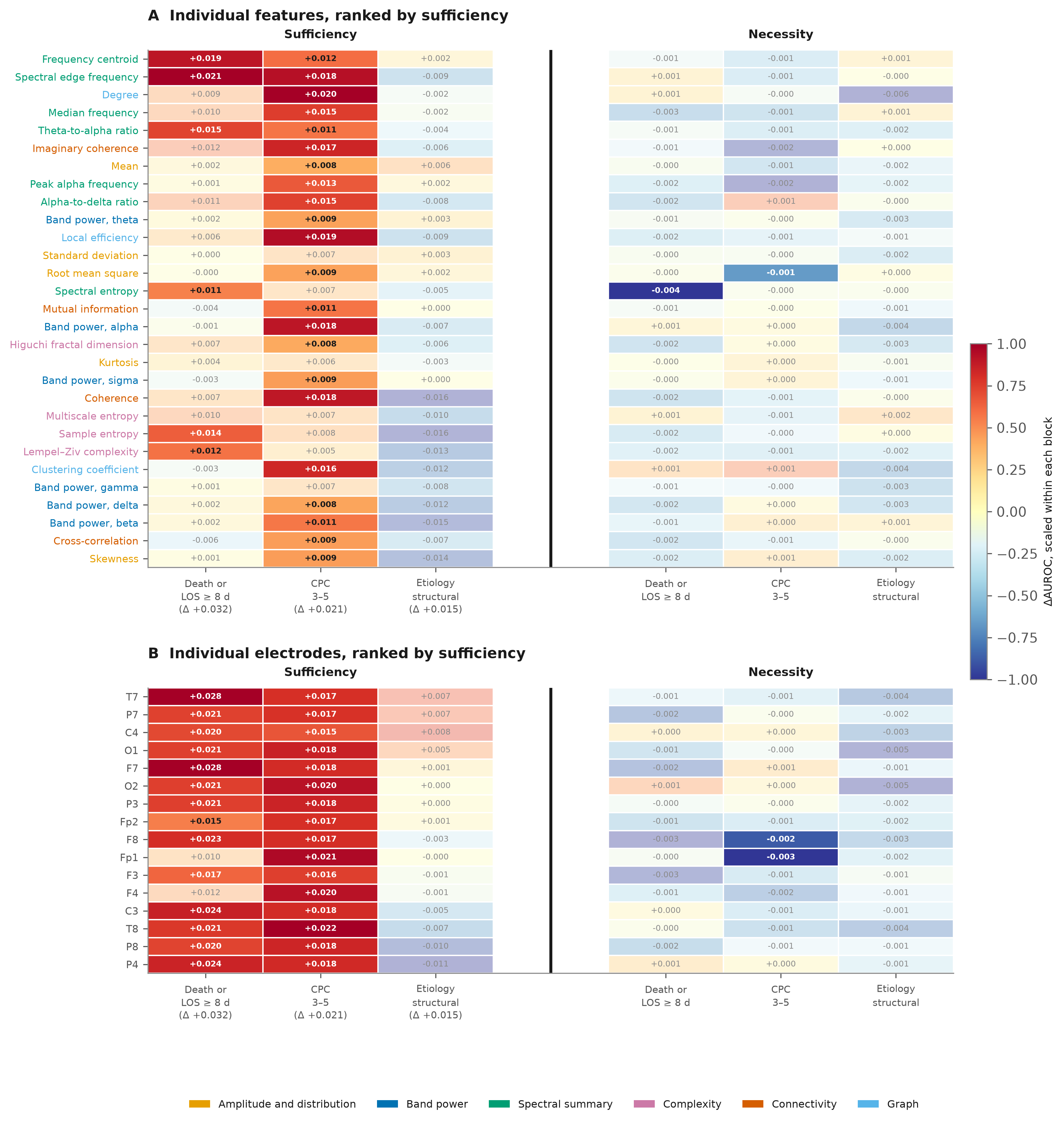

(A) Individual EEG features (n = 29) and (B) electrodes (n = 16), ranked by sufficiency (ΔAUROC after adding each component alone to the clinical model). Necessity is the AUROC change after removal from the full representation. Gray cells indicate patient-level bootstrap CIs including zero. ΔAUROC, increment in area under the receiver operating characteristic curve over the clinical model; CI, confidence interval; CPC, Cerebral Performance Category; LOS, length of stay.
